# The prolyl hydroxylase inhibitor roxadustat increases ventilation and pulmonary artery pressure at rest and in hypoxia in healthy humans

**DOI:** 10.64898/2026.12.24.26371371

**Authors:** Mary E Slingo, Nick P Talbot, Graham Richmond, Jessica Luiz Segel, Mayra Vera Aviles, Peter A Robbins

**Author notes:** Corresponding author: Mary E Slingo, Sherrington Building, Parks Road, Oxford OX1 3PT, UK.

## Abstract

**Background:** Roxadustat, an oral inhibitor of the hypoxia-inducible factor (HIF) prolyl hydroxylases, is an emerging treatment for renal anemia and has a broadening scope of interest. However, beyond erythropoiesis, HIF regulates a wide range of transcriptional responses to hypoxia and has profound effects on integrative physiology – including regulating the sensitivity of the ventilatory and pulmonary vascular responses to hypoxia. An improved understanding of the pleiotropic actions of prolyl hydroxylase inhibitors is urgently needed. We therefore conducted the first detailed study in humans investigating the effects of roxadustat on ventilatory and pulmonary vascular control.

**Methods:** We performed a randomized, double-blind, placebo-controlled, crossover study of 12 healthy volunteers taking a single 200 mg dose of roxadustat. Six hours post-dose participants breathed through a mouthpiece and end-tidal forcing was used to control alveolar O_2_ and CO_2_ levels. Pulmonary ventilation was measured and pulmonary artery systolic pressure determined with transthoracic echocardiography during normoxia and during acute isocapnic hypoxia (end-tidal O_2_ 60 mmHg). This was repeated after two hours of sustained hypoxia in a chamber.

**Findings:** A single dose of roxadustat significantly increased baseline ventilation and pulmonary vascular tone, and augmented the responses of both to hypoxia. Several participants noted an increase in their work of breathing, which for some approached their limit of tolerance.

**Interpretation:** A single dose of roxadustat induced a substantial disturbance of cardiorespiratory physiology, with features similar to those seen during acclimatisation to the hypoxia of high altitude. Further studies investigating the effects of sustained dosing are needed.

**Funding:** Medical Research Council

## Introduction

All animal life requires molecular oxygen as the terminal electron acceptor in aerobic energy production, and animals have evolved sophisticated mechanisms to detect and react to changes in both local and systemic oxygen availability. Central to this process is the highly conserved transcription factor hypoxia-inducible factor (HIF). HIF is known as the ‘master regulator’ of oxygen homeostasis, and it is thought to be responsible for the majority of adaptive transcriptional changes that take place in response to hypoxia. HIF has widespread effects on integrated processes, including erythropoiesis, metabolism, immune function, pulmonary vasoreactivity, and ventilatory control. Indeed, the conservation of the HIF pathway components throughout evolution and the convergence of adaptive genetic signatures in hypoxia-tolerant species (including *Homo sapiens*) underscore the critical importance of oxygen-sensing to multicellular life (1, 2).

HIF is a heterodimer, and the stability of the HIF-α subunit is regulated by oxygen-dependent prolyl hydroxylation (by prolyl hydroxylase domain proteins, PHDs), enabling recognition by the von Hippel–Lindau (VHL) ubiquitin E3 ligase with subsequent degradation by the ubiquitin–proteasome pathway (3). During hypoxia, the enzymatic process is inhibited and HIF-α is able to accumulate. This hydroxylation step therefore provides a mechanism that directly transduces changes in oxygen availability to altered gene expression, regulating transcription to help balance oxygen supply and demand. Studies in patients and animal models with lifelong activation of the HIF pathway, via mutations in the key pathway components (HIF, PHD, VHL), have highlighted the critical role that HIF plays in normal physiology. In particular, multiple studies have demonstrated the importance of HIF in setting both baseline ventilation and pulmonary vascular tone, and in regulating the sensitivity of the ventilatory and pulmonary vascular responses to both acute and sustained hypoxia, for example during acclimatisation to the hypoxia of high altitude (4–10).

Whilst highly informative, patients with germline mutations in the HIF pathway are rare and their phenotype reflects lifelong HIF activation. However, over the past decade novel pharmacological approaches to the stabilisation of HIF in the absence of hypoxia have been developed. For example, the oral HIF prolyl hydroxylase inhibitors (HIF-PHIs) have now completed clinical trials for the treatment of renal anaemia, and six of these agents are approved for marketing and usage world-wide, including roxadustat in the UK for patients not on dialysis (11). In addition, there is significant interest in expanding the therapeutic scope of the HIF-PHIs beyond anaemia, with translational studies in critical care, acute myocardial infarction, solid organ transplantation, and preconditioning before major surgery (12–15).

As a result, increasing numbers of patients are now receiving these agents in the clinical setting. However, their potential impact on complex integrative physiology, particularly when combined with hypoxia, remains under-recognized and under-studied (16, 17). To date, no detailed studies of the effects of HIF-PHIs and hypoxia in humans have been published, and it is not known to what extent acute pharmacological activation of the HIF pathway phenocopies the effects seen in humans with rare genetic mutations. These studies are vital if the full potential of the novel HIF-PHIs is to be realised, for a more complete understanding of the outcomes of ongoing clinical trials, and for identifying as-yet unrealised clinical applications or groups who may be at risk of adverse events. We have therefore completed the first detailed study in humans exploring the acute ventilatory and pulmonary vascular effects of pharmacological activation of the HIF pathway.

## Methods

This was an investigator-initiated prospective, randomized, double-blind, placebo-controlled, crossover physiology study in healthy volunteers. Participants were studied twice, with at least two weeks between study days. This interval was chosen for several reasons. First, pharmacokinetic studies in healthy humans have demonstrated that plasma roxadustat levels return to baseline within 48 hours of single (and indeed repeat) doses of 200 mg (18). Second, the mean erythropoietin (EPO) concentration also returns to baseline within 36-48 hours of a single 200 mg dose (18). Finally, previous work has demonstrated that one week is sufficient for full wash out of the pulmonary vascular effects of a six-hour exposure to sustained hypoxia (19).

The 200 mg dose of roxadustat was chosen because early-phase clinical trials provided robust pharmacokinetic and pharmacodynamic data for this dose, enabling us to design an experimental protocol likely to capture a peak effect at the appropriate timepoint, and providing a robust comparator for erythropoietin induction in our study group (18).

### Inclusion and exclusion criteria

Figure 1 summarizes the recruitment process. Inclusion criteria were: aged 19 years or over; no significant medical problems/medication/supplements; iron replete with normal hemoglobin. Exclusion criteria were: pregnancy/breastfeeding; combined oral contraceptive pill; previous venous thromboembolism; contraindications to roxadustat; excursions to altitude above 2500 m within one month; air travel over four hours duration within one week. Each participant attended for a screening visit. Echocardiography was performed and, if clear tricuspid regurgitation (TR) was detected and the peak jet velocity could be reliably identified and measured, allowing estimation of pulmonary artery systolic pressure (PASP), blood for full blood count and iron indices was taken and analyzed in a standard clinical laboratory (John Radcliffe Hospital, Oxford). Iron deficiency is known to augment the pulmonary vascular response to hypoxia, probably through inhibition of the HIF-PHIs (19–21), and individuals with iron deficiency were therefore excluded.

**Figure 1:**
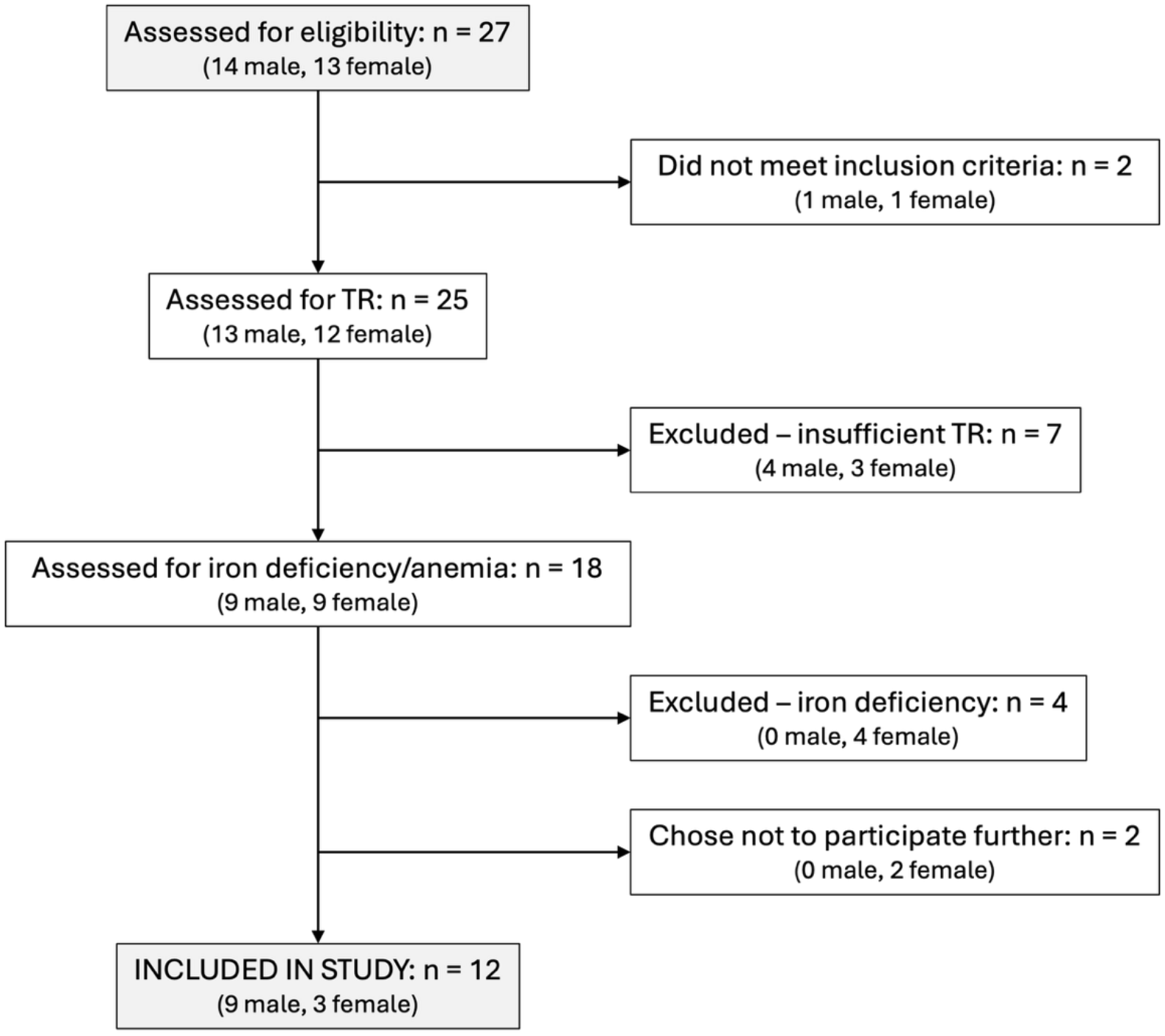
Recruitment flow diagram. Twenty-seven healthy volunteers were assessed for eligibility. Seven volunteers were excluded due to having insufficient tricuspid regurgitation (TR) for the estimation of pulmonary artery systolic pressure on transthoracic echocardiography. Four further female participants were excluded due to iron deficiency. A total of twelve participants were included in the study – nine male, three female.

### Study day

Figure 2 summarises the protocol. Participants abstained from caffeine on experimental days, but otherwise ate and drank normally. They attended the laboratory at 07:30 for a pregnancy test (females), baseline echocardiography and venous blood sampling.

**Figure 2:**
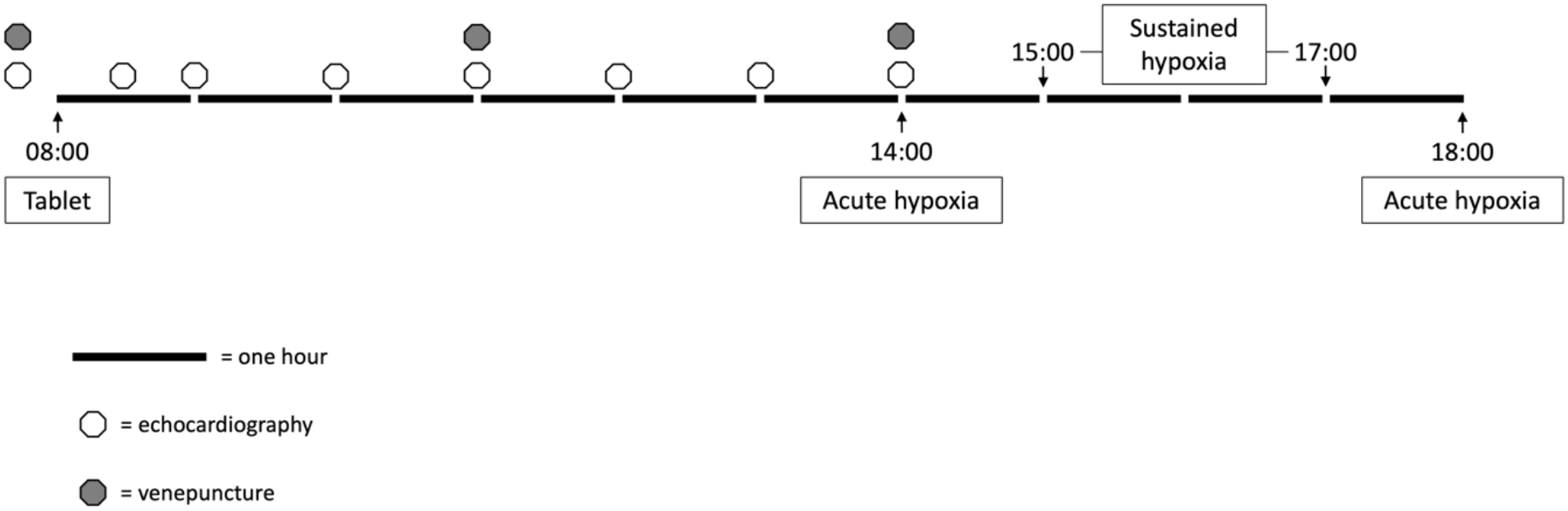
Outline of study day. The participants attended the laboratory at 07:30 – female participants undertook a pregnancy test, and all participants had baseline echocardiography and venous blood sampling. At 08:00 either a 200 mg dose of roxadustat or sucrose placebo was taken. From 08:00 until 14:00 serial echocardiography was performed – every 30 minutes for the first hour, then every hour thereafter. Venous blood sampling was performed at three and six hours post-dose. At 14:00 participants underwent the first acute isocapnic hypoxia challenge followed by two hours of sustained poikilocapnic hypoxia in a purpose-built chamber from 15:00 – 17:00. A second identical acute hypoxia challenge completed the study day.

At 08:00 either 200 mg roxadustat (Astellas Pharma Inc.) or a sucrose placebo (Placebo World) was taken. Participants and investigators involved in data collection were blinded to the order of the study days. From 08:00 until 14:00 echocardiography was performed every 30 minutes for the first hour, then every hour thereafter. Venous blood sampling occurred three and six hours post-dose. Serum and plasma were obtained by centrifugation and frozen at –80°C. Erythropoietin (EPO) and Endothelin-1 (ET-1) were subsequently measured by ELISA in accordance with the manufacturer’s instructions (Bio-Techne Ltd, UK). At 14:00 participants underwent a 10-min exposure to isocapnic hypoxia, followed by two hours of sustained poikilocapnic hypoxia in a purpose-built chamber from 15:00 – 17:00, and then a second identical 10-min exposure to acute isocapnic hypoxia.

### Use of echocardiography for estimation of PASP

Echocardiography (Vivid IQ, GE Healthcare) was used to determine PASP using a standard method (19). Participants rested on a customized couch in the left lateral position while the maximum systolic pressure across the tricuspid valve (ΔPmax) was determined from an apical 4-chamber view of the heart using continuous wave Doppler. PASP was calculated by the addition of 5 mmHg, as an estimate of right atrial pressure, to ΔPmax (19). Only those participants with easily-measurable and reproducible TR, in the study position, were included in the study (Figure 1). This non-invasive method is well-established, with excellent inter- and intra-observer variability and also excellent correlation with invasive measurements via pulmonary artery catheter (reviewed in detail (19)). It has been used for many years in our (and other’s) laboratories including the seminal work on volunteers undergoing varying durations of acute and sustained hypoxia, and on patients with mutations in the HIF pathway components (7–9, 20, 22–26).

### Acute hypoxia protocol

Participants reclined in the left lateral position and breathed through a mouthpiece. Gas control was achieved using dynamic end-tidal forcing (27), using a novel in-airway molecular flow sensor (28) for measurement of respiratory gas composition. Heart rate and SpO_2_ were recorded continuously, and echocardiography performed throughout. The exposure comprised 5 minutes euoxia (end-tidal partial pressure of oxygen, PETO_2_, 100 mmHg), 10 minutes hypoxia, then 5 minutes euoxia. The end-tidal partial pressure of carbon dioxide (PETCO_2_) was maintained 1-2 mmHg above each participant’s baseline value throughout (7), with the same value used for all four challenges.

The first participant was studied at the intended PETO_2_ of 50 mmHg which is a standard stimulus for studies of this nature. However, the next participant’s first exposure to this stimulus (later revealed as the study day on which they received roxadustat) was terminated shortly after the onset of hypoxia due to intolerable breathlessness. This participant completed a milder protocol of PETO_2_ 70 mmHg (7) during acute hypoxia challenges, and 60 mmHg during the chamber exposure. All subsequent participants were studied using PETO_2_ 60 mmHg for both the acute (mean SpO_2_ 92.3%; 95% CI, 91.7-92.9%) and sustained (chamber) exposures.

Ventilation, heart rate and SpO_2_ were averaged over 30-second intervals; PASP was averaged every minute (from a maximum of five separate measurements of TR jet velocity within each minute interval). The values used for analysis were the averages for the final two minutes under each condition, unless no suitable Doppler envelopes were available within these periods, in which case the closest available value was used.

### Sustained hypoxia

Participants underwent two hours of sustained poikilocapnic hypoxia in a purpose-built normobaric chamber (29), in order to induce ventilatory and pulmonary vascular acclimatisation. PETO_2_ and PETCO_2_ were monitored continuously via nasal cannulae (Draeger Vista 102S); SpO_2_ and heart rate were recorded throughout. Data were recorded every five minutes, and averaged over the two hours for analysis. Nitrogen and oxygen were introduced manually as needed via a rapid fan-mixing system, to maintain the target PETO_2_ of 60 mmHg (50 mmHg was used for the first participant and the protocol changed to a milder hypoxic stimulus as outlined above). Participants were provided with light refreshment, and could mobilize within the chamber and enjoy audiovisual entertainment.

### Randomisation and blinding

Block randomisation (Sealed Envelope Ltd) was used to determine the order of study days and the dose of roxadustat/placebo was placed in a sealed envelope by a laboratory member not involved in primary data collection or analysis (PAR). Participants and investigators remained blinded until completion of the study and the primary analysis.

### Statistics

For comparisons between groups at baseline; at six hours post-dose (EPO and ET-1); between parameters in euoxia or acute hypoxia - paired *t*-tests were used.

Changes in PASP over the first six hours were assessed using repeated measures analysis of variance (ANOVA). Comparisons between roxadustat and placebo in acute hypoxia, after sustained hypoxia in the chamber, were made using ANOVA. Correlations were assessed using Pearson’s correlation coefficient. Statistical significance was assumed when *p* < 0.05; IBM SPSS Statistics was used throughout. Data were analyzed by MS, NPT and PAR (after unblinding).

### Study approval

Participants were recruited through local advertisements and word-of-mouth, and provided written informed consent prior to participation. The University of Oxford Medical Sciences Interdivisional Research Ethics Committee (MS IDREC) approved the study, which was conducted in accordance with the Declaration of Helsinki. It was prospectively registered with the ISRCTN UK Trials Registry; ISRCTN67730811.

### Funding

This study was funded by the Medical Research Council UK. The funder had no role in the design, conduct, or interpretation of the study.

## Results

Twelve healthy individuals, nine male and three female, were included in the study (Figure 1). Their baseline characteristics and laboratory blood results are given in Table 1 – all individuals were iron replete with normal hemoglobin.

**Table 1:** Baseline participant characteristics. Values are mean ± SD unless otherwise indicated.

| **Characteristic** | **Value** | **Normal range** |
|---|---|---|
| Male sex : Female sex, number (%) | 9 (75) : 3 (25) | - |
| Age (years) | 25.7 ± 7.8 | - |
| BMI (kg m<sup>-2</sup>) | 22.2 ± 2.7 | - |
| Hemoglobin (g L<sup>-1</sup>) | 145.3 ± 10.7 | 130 – 170 |
| Serum iron (μmol L<sup>-1</sup>) | 22.5 ± 4.6 | 14 - 31 |
| Transferrin (g L<sup>-1</sup>) | 2.7 ± 0.4 | 1.8 – 3.6 |
| Transferrin saturation (%) | 33.8 ± 7.5 | 16 - 50 |
| Ferritin (μg L<sup>-1</sup>) | 97.1 ± 84.8 | 30 – 336 |

### Changes in pulmonary artery pressure during normoxia

Baseline pulmonary artery systolic pressure (PASP) was normal, and did not differ between study days. After 200 mg roxadustat PASP rose progressively, reaching a peak (29.3 mmHg) at five hours post-dose (Figure 3A; repeated measures ANOVA; *p* < 0.001 for effect of roxadustat; all 12 participants). This corresponded to a roxadustat-induced increase of 4.2 mmHg (95% CI, 3.0-5.3 mmHg; paired *t*-test; *p* < 0.001), compared with the change after placebo.

**Figure 3:**
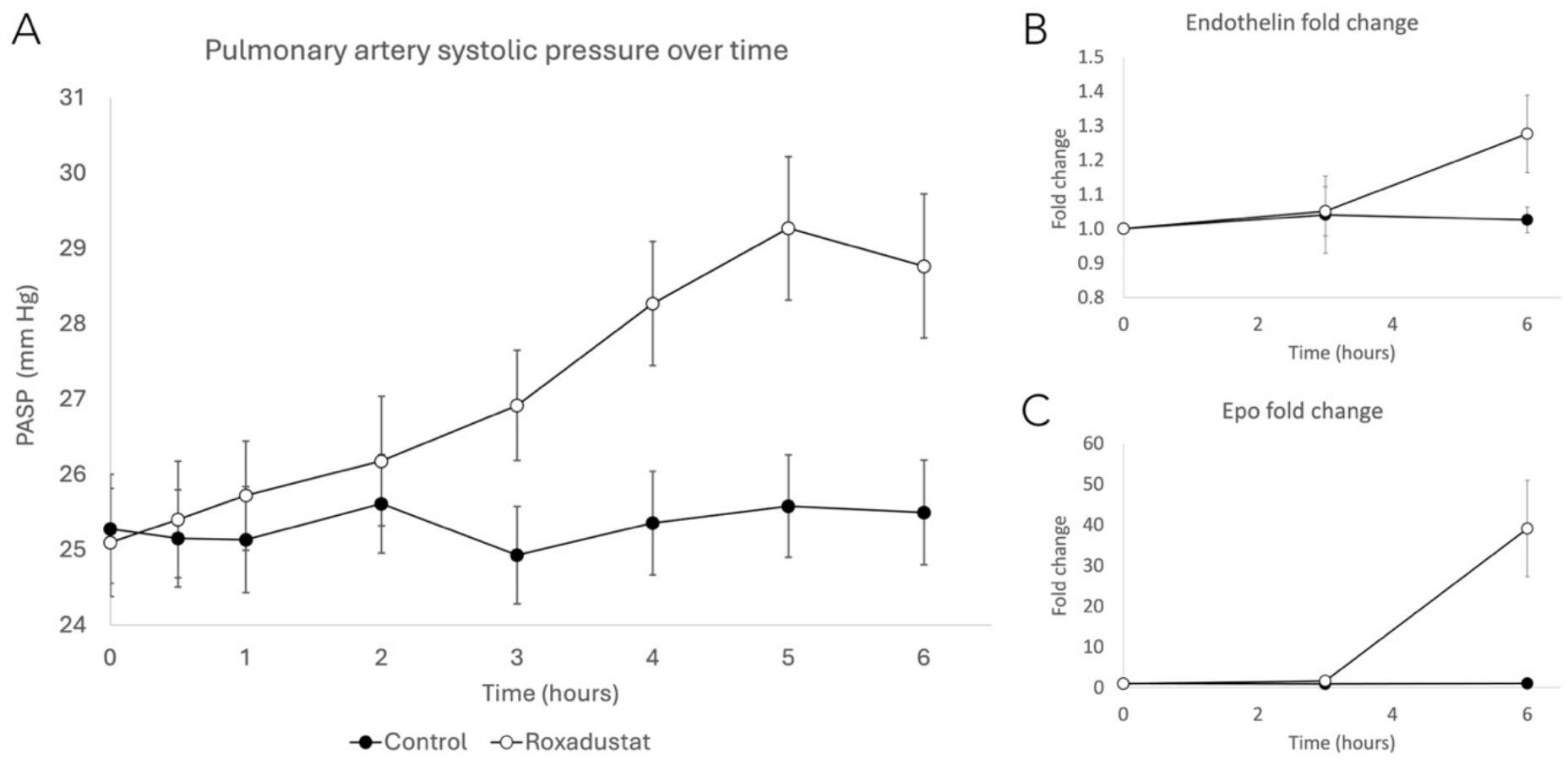
Echocardiographic and plasma changes after roxadustat (before hypoxia). Mean ± SEM. Closed circles represent control; open circles represent roxadustat. Baseline PASP did not differ between study days (mean control vs. roxadustat: 25.3 vs. 25.1 mmHg; *p* = 0.37). Pulmonary artery systolic pressure (PASP) rose progressively after a single dose of roxadustat, reaching a peak at five hours post-dose (3A; repeated measures ANOVA; *p* < 0.001 for effect of roxadustat; all 12 participants). There was a small but significant increase in plasma ET-1 at six hours (3B; fold change from baseline 1.28 for roxadustat (95% CI 1.03 – 1.53) vs 1.01 for placebo (95% CI 0.91 – 1.11); *p* = 0.03; ten participants; paired *t-*test) and a substantial increase in plasma erythropoietin (3C; fold change from baseline 39.1 for roxadustat (95% CI 12.8 – 65.5) vs 1.0 for placebo (95% CI 0.9 – 1.2); *p* < 0.01; eleven participants; paired *t*-test). One participant declined the final blood sample; one participant had plasma ET-1 concentrations below the detectable range and was excluded from this analysis.

### Changes in plasma EPO and ET-1 in normoxia

Baseline plasma concentrations of EPO and ET-1 did not differ between study days. In keeping with previous studies (18), 200 mg roxadustat induced a robust increase in plasma EPO at six hours (Figure 3C; fold change from baseline 39.1 for roxadustat (95% CI 12.8 – 65.5) vs 1.0 for placebo (95% CI 0.9 – 1.2); *p* < 0.01; eleven participants; paired *t*-test). A novel finding from this study was the small but significant increase in plasma ET-1 at six hours (Figure 3B; fold change from baseline 1.28 for roxadustat (95% CI 1.03 – 1.53) vs 1.01 for placebo (95% CI 0.91 – 1.11); *p* = 0.03; ten participants; paired *t-*test). This is in keeping with the increase in ET-1 seen in healthy humans after 6 hours exposure to hypoxia (30).

### Responses to first acute hypoxia

Participants underwent the first acute isocapnic hypoxia challenge six hours after the dose of roxadustat/placebo. During the first 5 minutes of isocapnic euoxia, baseline heart rate, ventilation and PASP were significantly increased in those receiving roxadustat (Figures 4A/C/E; Table 2).

**Figure 4:**
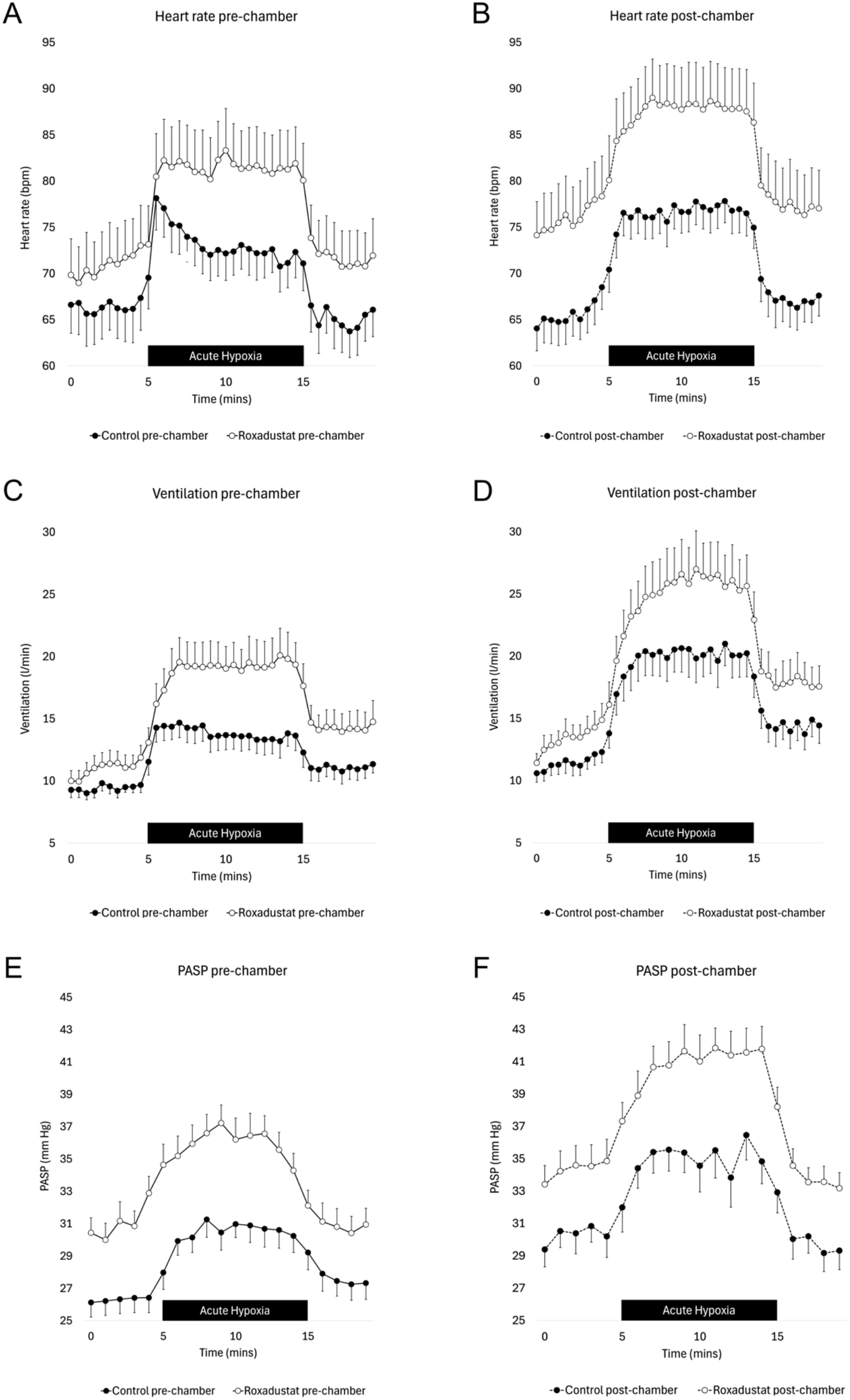
Responses to acute hypoxia. Data for all 12 participants shown as mean ± SEM (10 were studied at end-tidal pO_2_ 60 mmHg; one was studied at 50 mmHg.; one was studied at 70 mmHg). Closed circles represent control; open circles represent roxadustat.

**Table 2:** Responses to acute and sustained hypoxia. Values are mean ± 95% CI. Values for euoxia are taken as the average of minutes 3 – 5 (last 2 minutes of euoxia). Values for acute hypoxia are taken as the average of minutes 13 – 15 (last 2 minutes of hypoxia).

| **First acute hypoxia challenge** |  |  |  |
| **Baseline (euoxia)** |  |  |  |
|  | **Control** | **Roxadustat** | ***p* values** |
|---|---|---|---|
| Heart rate (bpm) | **66.4** (59.0 – 73.9) | **71.9** (63.0 – 80.8) | **0.047**\* |
| Ventilation (Lmin<sup>-1</sup>) | **9.5** (8.4 – 10.6) | **11.4** (9.3 – 13.4) | **0.02**\* |
| PASP (mmHg) | **26.4** (24.4 – 28.4) | **31.0** (28.7 – 33.2) | **< 0.001**\* |
| **Acute hypoxia** |  |  |  |
| Heart rate (bpm) | **71.7** (65.9 – 77.5) | **81.3** (72.3 – 90.4) | **0.003**\* |
| Ventilation (Lmin<sup>-1</sup>) | **13.5** (11.0.- 16.0) | **19.6** (15.1 – 24.1) | **0.002**\* |
| PASP (mmHg) | **30.4** (28.1 – 32.8) | **35.7** (33.2 – 38.2) | **< 0.001**\* |
| **Sustained hypoxia (chamber)** |  |  |  |
| Heart rate (bpm) | **72.7** (66.8 – 78.5) | **81.9** (72.3 – 91.5) | **0.006**\* |
| PETCO<sub>2</sub> (mmHg) | **36.8** (35.0 – 38.5) | **34.5** (32.2 – 36.8) | **0.001**\* |
| **Second acute hypoxia challenge** |  |  |  |
| **Baseline (euoxia)** |  |  |  |
| Heart rate (bpm) | **66.7** (61.5 – 71.8) | **77.4** (68.3 – 86.5) | **0.03** (roxadustat)\*\*<br>0.43 (chamber)<br>0.47 (interaction) |
| Ventilation (Lmin<sup>-1</sup>) | **11.8** (10.1 – 13.6) | **14.1** (11.5 – 16.8) | **0.02** (roxadustat)\*\*<br>**0.007** (chamber)<br>0.82 (interaction) |
| PASP (mmHg) | **30.1** (27.4 – 32.7) | **34.7** (31.8 – 37.6) | **< 0.001** (roxadustat)\*\*<br>**0.002** (chamber)<br>0.97 (interaction) |
| **Acute hypoxia** |  |  |  |
| Heart rate (bpm) | **77.0** (71.8 – 82.2) | **87.8** (78.0 – 97.4) | **0.006** (roxadustat)\*\*<br>0.10 (chamber)<br>0.88 (interaction) |
| Ventilation (Lmin<sup>-1</sup>) | **20.3** (16.5 – 24.2) | **25.6** (19.9 – 31.3) | **0.005** (roxadustat)\*\*<br>**0.002** (chamber)<br>0.84 (interaction) |
| PASP (mmHg) | **34.3** (30.6 – 38.0) | **41.0** (38.1 – 43.9) | **< 0.001** (roxadustat)\*\*<br>**0.001** (chamber)<br>0.58 (interaction) |

During isocapnic hypoxia, heart rate (HR), ventilation, and PASP increased on both study days, but the increase for each parameter was significantly larger after roxadustat. The percentage increase in minute ventilation during hypoxia (i.e. the hypoxic ventilatory response, HVR) was 43% (95% CI 24-62%) after placebo and 72% (95% CI 53-91%) after roxadustat (*p* = 0.002). There was a strong correlation between an individual’s HVR on the placebo day and the corresponding value on the roxadustat day (Pearson r = 0.7; *p* = 0.02). These outcomes were unaltered if the participants studied at 50 and 70 mmHg were excluded (see Methods).

### Responses to sustained hypoxia

All 12 participants completed the two-hour sustained hypoxia exposure, which was well tolerated with no symptoms of altitude sickness. The mean PETO_2_ (*p* = 0.40) and SpO2 (*p* = 1.0) in the chamber did not vary between the study days, confirming uniform stimuli. In contrast, the mean P_ET_CO_2_ was significantly lower during sustained hypoxia after roxadustat, compared with placebo, indicating increased ventilation (Table 2; Figure 5). Roxadustat also significantly increased the mean HR (Table 2; Figure 5). These outcomes were unaltered if the participant studied at 50 mmHg was excluded.

**Figure 5:**
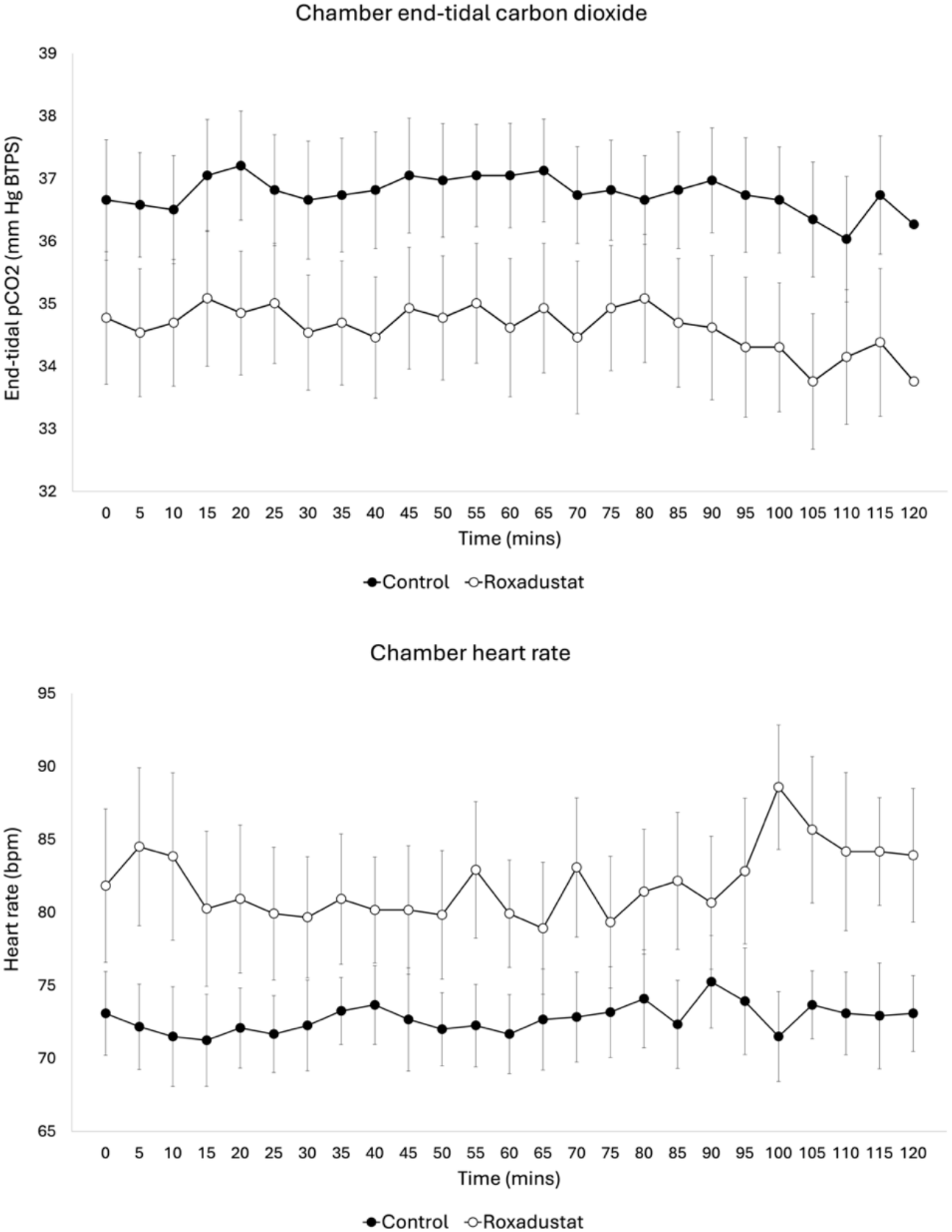
End-tidal CO_2_ and heart rate during sustained hypoxia. Data for all 12 participants shown as mean ± SEM (11 were studied at end-tidal pO_2_ 60 mmHg; one was studied at 50 mmHg. All results remain significant if this individual is excluded). Closed circles represent control; open circles represent roxadustat. Roxadustat resulted in a significantly lower end-tidal pCO_2_ (indicating elevated ventilation), and significantly increased heart rate during sustained hypoxia.

Responses to the first acute hypoxia challenge, prior to sustained hypoxia in the chamber, are shown on the left (4A, heart rate; 4C, ventilation; 4E, pulmonary artery systolic pressure (PASP)). Responses for the second acute hypoxia challenge, after sustained hypoxia in the chamber, are shown on the right (4B, heart rate; 4D, ventilation; 4F, PASP). Values for euoxia are taken as the average of minutes 3 – 5. Values for hypoxia are taken as the average of minutes 13 – 15. See main text and Table 2 for detail.

### Responses to second acute hypoxia, following sustained hypoxia

Resting ventilation in euoxia was significantly increased after the chamber on both study days, and this rise was greater after roxadustat (Figure 4D, Table 2). During acute isocapnic hypoxia, ventilation was also significantly greater after the chamber on both study days, and this effect was again enhanced by roxadustat, reaching a peak of 25.6 Lmin^-1^ (Figure 4D, Table 2). Similarly, resting PASP in euoxia was significantly increased after the chamber on both study days, and this rise was greater after roxadustat (Figure 4F, Table 2). PASP in acute isocapnic hypoxia was also significantly greater after the chamber on both study days, and this effect was again enhanced further by roxadustat, reaching a peak of 41.0 mmHg (Figure 4F, Table 2). Resting heart rate both during euoxia and during acute isocapnic hypoxia was significantly increased after the chamber exposure on the roxadustat day, but not on the placebo day (Figure 4B, Table 2). These outcomes were unaffected if those studied at 50 and 70 mmHg were excluded.

## Discussion

In this study, we have demonstrated that a single dose of a HIF-PHI in humans substantially increases baseline ventilation, pulmonary vascular tone, and heart rate (the latter in keeping with previous studies (18)), and enhances the sensitivity of the cardiorespiratory response to acute and sustained hypoxia. Whilst the weight of evidence from patients and animal models with mutations in the key HIF pathway components would indicate that HIF-PHIs are likely to have a profound effect on cardiopulmonary physiology, this is the first study to investigate this in detail in healthy humans. Furthermore, the rapidity of the effects seen in our study is noteworthy. PASP began to rise only three hours after a single dose of roxadustat, in keeping with the timescale of gene induction, and increased levels of endothelin-1 (a potent paracrine pulmonary vasoconstrictor) were detectable after six hours - comparable to increases seen in hypoxia (30).

These findings have important implications. An estimated 700 million people worldwide have CKD (31), and anaemia is common (32), meaning that very large numbers of patients are already eligible for HIF-PHIs. Moreover, with the popularity and scope of these drugs increasing beyond the renal population, it is likely that the number of patients living with sustained HIF pathway activation will continue to grow. Many of these patients will have significant cardiorespiratory comorbidity, which might make them particularly vulnerable to extra-renal manifestations of HIF-PHIs.

In our study in healthy volunteers, the pulmonary vascular effects of roxadustat were modest whilst breathing air at rest, but were substantially greater during hypoxia. In contrast, one previous study in humans has measured PASP using echocardiography in healthy participants during hypoxia following five days of daprodustat (NCT01673555), and reported ‘no increase in basal PASP or hypoxic pulmonary vasoconstriction’. However, this finding was published only in a narrative abstract form and no primary data are available for review. It is noteworthy that the hypoxic stimulus was very mild (recorded as 15% O_2_ in the trial registry and 13% O_2_ in the abstract, compared with ∼11% in our study) and the end tidal CO_2_ was not controlled, meaning that hypoxia may have been accompanied by significant hypocapnia (33). In contrast, our study used a robust, well-established protocol for interrogating the effects of HIF activation and hypoxia on cardiorespiratory physiology. Therefore, the finding of increased PASP, particularly in hypoxia, could have particular implications for patients living with CKD and chronic respiratory disease such as COPD or pulmonary fibrosis. In both groups, pulmonary hypertension is common and is associated with poor clinical outcomes (34, 35). These patients may be hypoxic even at rest, and both hypoxia and pulmonary hypertension typically worsen with exercise. In this group, a further increase in pulmonary vascular reactivity following roxadustat is likely to be poorly tolerated.

An increase in pulmonary artery pressure could also be a concern for patients living with cardiac disease. It is notable that a recent study of daprodustat demonstrated increased NT-proBNP in a cohort of patients with heart failure and CKD (36), and patients receiving roxadustat prior to major surgery had a greater incidence of myocardial injury compared to those receiving placebo (15). In addition, a case of severe pulmonary hypertension with roxadustat has been reported (37). In contrast, two previous industry-authored studies have reported unaltered echocardiographic indices after 24 weeks’ dosing of daprodustat (38, 39). However, a number of the findings reported in the supplemental data make this conclusion difficult to interpret. First, a very large range of non-physiological estimated PASP values; second, unexplained substantial changes in PASP over time even in the control group; and third, two adverse event reports of pulmonary hypertension in patients on hemodialysis taking daprodustat (38).

It is also important to highlight that iron deficiency, which is extremely common, is known to augment the pulmonary vascular response to hypoxia, probably through inhibition of the HIF-PHIs (19–21). Conversely, in healthy volunteers, intravenous iron produces a longstanding reduction in the pulmonary vascular response to hypoxia (40); and in patients with heart failure or COPD and iron deficiency, iron supplementation is associated with improved symptoms and enhanced exercise capacity, independent of any effects on hemoglobin (41, 42). Mechanistic insights have been provided by animal models, demonstrating that intracellular iron deficiency in pulmonary arterial smooth muscle cells (despite normal systemic iron levels) is sufficient to induce pulmonary arterial hypertension in mice, that this effect is exerted by endothelin-1, and that it can be corrected by intravenous iron (30).

These findings emphasise the importance of the interplay between hypoxia, iron deficiency, and the pulmonary circulation and underscore the need for careful attention to iron indices in individuals commencing HIF-PHIs. They also raise the possibility that additional intravenous iron and/or optimisation of coexistent respiratory disease (including avoidance of hypoxia) might reduce the risks of adverse pulmonary vascular effects in patients starting on this group of drugs. Our results also raise an important question about the tolerability of the moderate hypoxia associated with air travel or high altitude in this group (24).

The second key finding of our study is the marked increase in ventilation and dyspnoea in hypoxia after roxadustat. It has been over 100 years since the first descriptions of what we now know as the acute hypoxic ventilatory response (HVR) and the process of ventilatory acclimatisation to hypoxia – both of which are mediated largely by the carotid body (4, 43). The initial response of the chemosensitive Type I cells of the carotid body occurs within seconds from the onset of hypoxia, causing a rapid rise in ventilation (particularly in isocapnia). If hypoxia is sustained, the process of ventilatory acclimatisation occurs, during which there is an enhancement of the amplitude of these chemoreceptor responses. This occurs more slowly, on a timescale of hours-days that is compatible with the activation of the HIF pathway and subsequent gene induction.

There is now a strong body of evidence supporting the critical role of HIF2a in carotid body chemosensitivity, and in mediating many of the features of ventilatory acclimatization to hypoxia (4). The first evidence for increased ventilatory sensitivity to hypoxia associated with general activation of the HIF pathway was obtained in humans with Chuvash polycythaemia (7) (and later also in the mouse model (6)), in which there is a hypomorphic mutation in the VHL gene. Later, similar findings were demonstrated in a patient with a mutation in the gene encoding PHD2 (8), and in mice (44), and subsequent studies elucidated the crucial role that HIF2a, but not HIF1a, plays within the carotid body (4). Moreover, hypoxaemia, in part due to impaired ventilatory control, is commonly observed in patients treated with the HIF2a inhibitors belzutifan (45) and imdatifan (46). It is notable, therefore, that our study demonstrates a marked increase in the acute hypoxic ventilatory response and the process of ventilatory acclimatisation within a few hours of a single dose of a HIF-PHI. Furthermore, we were required to moderate the acute hypoxia stimulus used in this study, due to intolerable breathlessness in one individual on a study day subsequently revealed as roxadustat.

Our study does have limitations. As the first detailed physiology study in humans, we focused on younger volunteers with no significant comorbidity and excluded participants with iron deficiency (with a consequent gender imbalance, due to the increased prevalence of iron deficiency in healthy young females). Therefore, our results may not be directly applicable to patients living with CKD.

We also administered a single 200 mg dose of roxadustat. This is in keeping with the doses used in phase I clinical trials which provided robust pharmacokinetic and pharmacodynamic data, enabling us to design an experimental protocol likely to capture a peak effect at the appropriate timepoint, and providing a robust comparator for erythropoietin induction in our study group (18). The choice of a single dose also enabled a robust randomised crossover design with an adequate washout period which is of particular importance in light of the known substantial inter-individual variability in the physiological responses to acute hypoxia (47). The initial dose used in patients with renal anaemia is typically 70 – 100 mg, three times per week and it is possible that these lower doses could have less impact on the cardiorespiratory response to hypoxia. However, it is also possible that sustained dosing over several weeks-months could result in greater gene induction and more substantial changes to physiology – and it is notable that pulmonary hypertension following roxadustat has already been reported (37). In addition, we have only studied one agent in a wider group of HIF-PHIs, and different agents are licensed in different countries (16). Finally, since invasive measurement of pulmonary haemodynamics and cardiac output is not appropriate in healthy volunteers in the research setting, we used a well-established echocardiographic method for measurement of PASP, which has been shown to be a sensitive marker of pulmonary vasoconstriction, but relatively insensitive to changes in cardiac output (48).

In conclusion, our study demonstrates that a single dose of the HIF prolyl hydroxylase inhibitor roxadustat induces a significant disturbance of cardiorespiratory physiology. This finding is likely to be an on-target effect, given the substantial weight of evidence supporting the crucial role of the HIF pathway in evolution and oxygen homeostasis. Further studies investigating the effects of sustained dosing are needed.

## Contributors

Designing research studies – MS, NT, PR

Conducting experiments – MS, NT, GR, JL, MA

Acquiring data – MS, NT, GR, JL, MA

Analyzing data – MS, NT, MA, PR

Providing reagents - MA

Writing the manuscript – MS, NT, PR

## Declaration of interests

No declarations to report.

## Acknowledgements

We are grateful to Prof. Samira Lakhal-Littleton for advice and laboratory space, and to all of our participants.

## Data availability

Individual de-identified participant data can be made available for scientific purposes upon submission of a reasonable request to the corresponding author.

## Notes

### Competing Interest Statement

The authors have declared no competing interest.

### Clinical Trial

Prospectively registered with the ISRCTN UK Trials Registry; ISRCTN67730811.

### Author Declarations

The University of Oxford Medical Sciences Interdivisional Research Ethics Committee (MS IDREC) gave ethical approval for this work.

